# Cohort profile: demographic and clinical characteristics of the FINALSUM cohort study of a novel magnetic resonance imaging (MRI) technique in amyotrophic lateral sclerosis (ALS) in a multi-centre setting

**DOI:** 10.64898/2026.12.17.26370734

**Authors:** Matthew G. Birkbeck, Charlotte J. Ilderton, Mathew Elameer, Andy Hamilton, Timothy L. Williams, James Alix, Martin T. Conwill, Christopher J. McDermott, Pamela J. Shaw, Paul A. Armitage, James Bashford, Gillian Kelly, John Biglands, Stuart Currie, Amr Tageldin, Martin R. Turner, James T Grist, Jennifer A. Macfarlane, Ian Morrison, Andrew M. Blamire, Roger G. Whittaker, the FINALSUM consortium

## Abstract

**Purpose:** Amyotrophic lateral sclerosis (ALS) is a typically a rapidly progressive neurodegenerative disease. The average time from first weakness to diagnosis in ALS is approximately 12 months. This may delay the provision of support. One of the pre-diagnostic signs of ALS is fasciculation (spontaneous contraction of muscle fibres). When not visible, it is detected via invasive needle electromyography. A non-invasive, scalable tool capable of detecting ALS at its earliest symptomatic stages might help to reduce diagnostic delay. We have developed motor unit MRI (MUMRI), a non-invasive MRI technique capable of detecting fasciculation. The FINALSUM study represents a real-world evaluation of MUMRI across six clinical and academic centres in the United Kingdom (UK).

**Participants:** Sixty-five adults with confirmed or suspected ALS underwent clinical assessment and magnetic resonance imaging using the MUMRI technique at a single time point. Where diagnosis was unknown at the time of scanning this was followed up prospectively.

**Findings to date:** This cohort profile describes the characteristics of the FINALSUM cohort. Radiography teams at the different centres were trained in the protocol by site visits from the chief investigator and an MR physicist. Of 94 participants screened for eligibility we successfully scanned 65 individuals across six centres. Participants tolerated the scan well and feedback collected included that they found it “relaxing” and “preferable to needle EMG”. We had a low rate of imaging failure with ∼ 4 % of individual images removed due to artefact, equipment or clinical issues.

**Future plans:** The following analysis will be performed for each image type: pulsed gradient spin echo (PGSE) MUMRI images will be analysed using custom-written scripts to segment skeletal muscles automatically and count the number of fasciculations (detected as signal voids) observed during the scan. For each subject a fasciculation rate will then be calculated per body region. Variance in the fasciculation rate between both scanner manufacturer and field strength will be measured. We will also explore specificity analysis of MUMRI by comparing fasciculation rate in participants with a confirmed diagnosis of ALS against those with disease mimics. Both T1 weighted and short tau inversion recovery (STIR) images will be qualitatively graded by a neuroradiologist to assess grade of muscle fat replacement and denervation respectively.

**Strengths and limitations of this study:**

- The FINALSUM study represents the first real-world evaluation of a novel MR imaging technique to non-invasively detect fasciculation which is one of the first signs of amyotrophic lateral sclerosis (ALS).
- The motor unit MRI (MUMRI) technique was implemented across six different centres and two different vendors (Siemens and GE) and five different models of scanner.
- We collected data in a limited number of participants with disease mimics. Whilst numbers are small, we will begin to use this data to establish the specificity of the MUMRI technique.
- The number of participants varied between sites; this will be accounted for in future statistical analysis.

## Introduction

Amyotrophic lateral sclerosis (ALS) is a progressive and incurable neurodegenerative disorder of the motor system. Median survival is 2-3 years of the symptomatic onset of muscle weakness ^1^. Despite many drug trials in ALS, only one drug Riluzole has demonstrated a modest survival prolonging effect and available for prescription in the United Kingdom (UK) ^2^. By the time an individual receives a diagnosis of ALS by a specialist neurologist they have spent on average 12 months waiting for a diagnosis, and have already lost ∼ 70% of their motor neurones ^3^. Earlier detection of ALS would potentially allow disease-modifying therapy to be applied before irreversible motor neuronal degeneration ^4^.

Initial symptoms of ALS are insidious. The UK Motor Neurone Disease Association (MNDA) “red flags” for GPs list over 20 possible early signs of ALS ^5^, but these rely on an index of suspicion in a primary care setting in what is a rare disorder. More than 30% of individuals ultimately diagnosed with ALS will have seen two or more hospital specialities before being seen by a neurologist ^6^. This delay has been identified as a potential contributor to poorer outcomes ^7^. Diagnostic delay may be compounded by the fact that tests such as needle electromyography generally only occur once a patient has been seen by a neurologist ^8^.

Magnetic resonance imaging (MRI) is currently used in the diagnostic work-up of ALS but has focussed on the brain and spine and is used to exclude mimics such as cervical spondylotic myeloradiculopathy ^9^ ^10^. Over the last 10 years researchers in Newcastle upon Tyne have developed a novel MRI scan called “motor unit MRI (MUMRI)”, which focuses on the skeletal muscle and can detect fasciculation (spontaneous contraction of muscle fibres), one of the earliest hallmark symptoms of ALS ^11–13^. MUMRI utilises the pulsed gradient spin echo (PGSE) MRI sequence which is sensitive to the motion of water within tissues and is available on every major scanner vendor. In MUMRI images fasciculation presents as transient signal voids in the skeletal muscle. These voids appear because when a motor unit fires and a group of muscle fibres contract there is a re-ordering of the water within the skeletal muscle tissue which is detected by the sequence, figure 1 ^13^. MUMRI has been shown to be 90% sensitive to detecting abnormal fasciculation in patients with a confirmed diagnosis of ALS when compared to controls ^14^.

**Figure 1:**
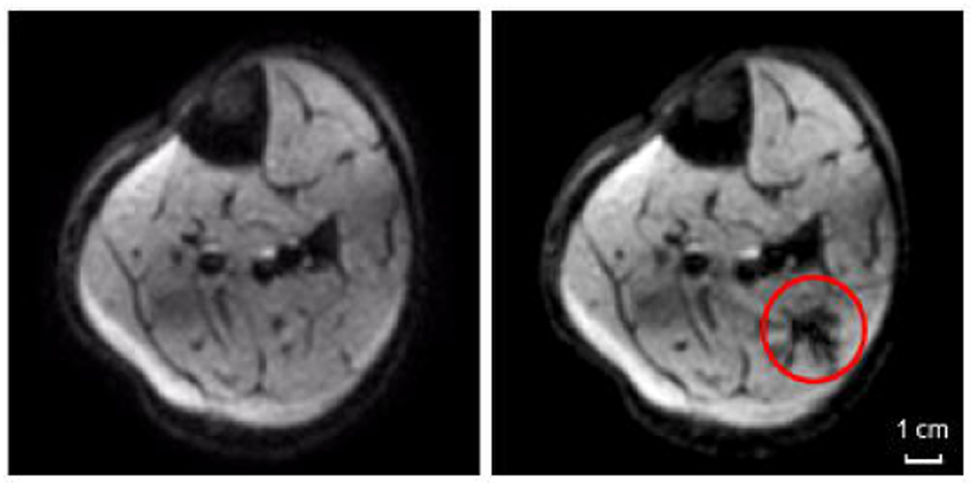
Two pulsed gradient spin echo (PGSE) images of the lower leg in cross section (approximately 8 cm below the knee). Images were acquired 1 second apart. The left-hand image shows no fasciculation. The right-hand image shows a fasciculation in the soleus muscle, marked by the red circle. Figure adapted from ^23^.

Whilst fasciculation is not currently part of the diagnostic criteria for ALS, it is a supporting criterion and is now accepted as evidence of denervation ^15^. Furthermore, its presence in multiple muscles is predictive of a poorer prognosis, and it has shown promise as an early biomarker of the disease ^11^ ^16^ ^17^. Compared to needle EMG, in the UK MRI is widely available and with the dawn of community diagnostic centres (CDCs) and some general practitioners (GPs) able to refer for MRI, patients have increasing access to scans closer to home and earlier than before ^18^. In the future it is hoped that MUMRI could be used either in a prospective study in patients suspected of MND from primary care, or as an adjunct to standard of care MRI to detect pathological fasciculations at the earliest stage, ruling in the disease and triggering a fast-track referral to neurology, significantly reducing the diagnostic delay in ALS.

However, first it is crucial that the feasibility of MUMRI is established across multiple centres, scanner vendors, field strengths and that the sensitivity and specificity of MUMRI is established. The **F**asciculation **IN a**myotrophic **l**ateral **s**clerosis **u**sing **M**UMRI (FINALSUM) study was designed to answer these questions. The aims of the study were to (1) assess fasciculation frequency across different field strengths and makes of MRI scanners and (2) begin to understand the sensitivity and specificity of the MUMRI technique by scanning patients with ALS mimics as well as those with a confirmed diagnosis of ALS. To that aim, a multi-centre network of both academic and clinical MRI units was established. This cohort profile describes the network of centres, successes and challenges of implementing the MUMRI technique, the participant demographics and their clinical characteristics.

### Cohort description Setting

The FINALSUM study was a cohort observational study which included six academic and clinical sites within the United Kingdom (Newcastle upon Tyne (lead site), Dundee, Sheffield, Leeds, Oxford and Kings College London). The study received a favourable ethical opinion from the HRA and Health and Care Research Wales (HCRW) (IRAS: 331986), the data collection period for the study was from December 2024–July 2026. We aimed to recruit 15 participants per centre.

The centres included in the cohort study had the following MRI scanners: Newcastle upon Tyne – Siemens 1.5T Sola, Dundee – Siemens 3T PrismaFit, Sheffield - General Electric (GE) 3T SIGNA PET/MR, Leeds – Siemens 3T Vida, Oxford – GE 3T SIGNA premier, Kings College London – Siemens 1.5T Sola and 3T Vida. The lead site already has retrospective data available from a Philips 3T Achieva X system ^14^.

Prior to activation the Chief Investigator and MR physicist travelled to each centre to implement and assess the feasibility of using the MUMRI scanning protocol on different makes and models of scanners. As healthy skeletal muscle also exhibits fasciculation (but at a lower rate than in ALS) ^19^, a member of the study team acted as the travelling body for phantom scans across all centres during the site set-up process to ensure adequate image quality and to identify any challenges with implementing the protocol across a range of scanner makes and models (note due to availability this was not the same member for each centre). For example, in some centres there was a dedicated shoulder coil available for imaging, whereas in other centres a flexible surface coil was used wrapped around the shoulder. Volitional tongue motion was managed through a standard set of instructions given to each site, allowing the patient time to swallow between imaging acquisitions. As we discuss below, we have involved patients from the outset of the current study, but we felt strongly that requesting the same patient to travel to each of the 6 centres to act as a phantom would be extremely burdensome and fatiguing given the limitations of the disease. Therefore, patients were not involved in the protocol implementation and site feasibility process.

### Eligibility Criteria

Participant recruitment was conducted by a local principal investigator at each site. Participants were recruited via secondary care clinics if they were aged 18 years or over and were willing and able to give informed consent. Participants also had to have a confirmed or suspected diagnosis of amyotrophic lateral sclerosis at the time of recruitment. Exclusion criteria included: contraindication to MRI scanning (e.g. presence of MR conditional implant such as a pacemaker, as this study was not part of the patients routine care); inability to lie flat in the MRI scanner; participants who are or may be pregnant; advanced disease stage (assessed via ALS revised functional rating scale (ALSFRS-R < 25), respiratory insufficiency (forced vital capacity (FVC < 60%); non-invasive ventilation or percutaneous gastrostomy feeding.

### Participant demographics

Between December 2024 and July 2026 participants were screened (n=94) and recruited into the FINALSUM study (n=65). Figure 2 demonstrates the process of screening participants, assessing eligibility, enrolment and drop out. The FINALSUM cohort age ranged from 33 to 83 years with a mean of 60 (SD = 12.1). The biological sex split of male to female in the FINALSUM cohort was 45:20.

**Figure 2:**
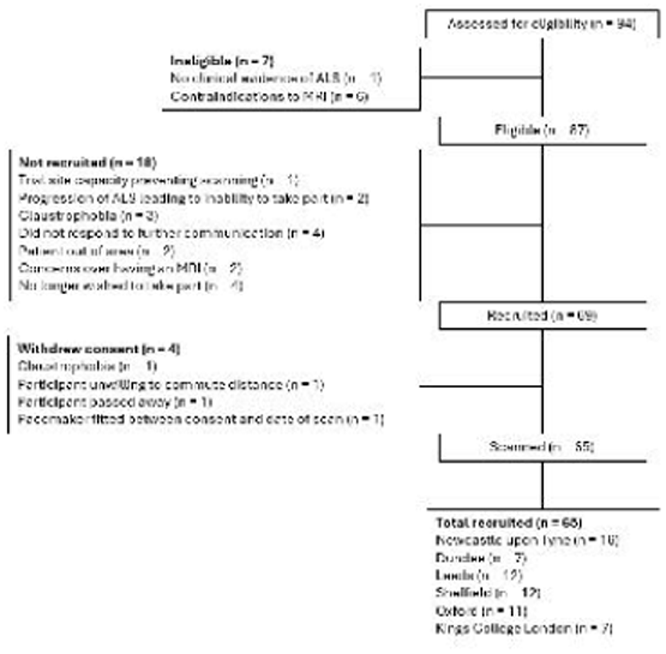
Flow chart demonstrating participant flow through the study. A total of 94 participants were assessed for eligibility. 7 participants were deemed ineligible to take part. 18 participants were lost between being established as eligible and consent to the study. A total of 69 participants were recruited, with a further 4 lost between consent and assessment. A total of 65 participants were assessed in the study.

### Procedures

Where possible, clinical assessment and MUMRI scan took place on the same day to limit the burden on participants. Protocol activities lasted approximately 2 hours in total. Participants were asked a series of questions to provide the clinician with enough information to complete the case report form such as age of disease onset, current medications, if known at the time of assessment type of ALS and or if it was a disease mimic. The clinician administered the revised ALS Functional Rating Scale (ALSFRS-R), and scores were recorded to grade disease severity. We also assessed for visual evidence of fasciculation in the bulbar, upper limb, thoracic, and lower limb muscles.

Participants then underwent an MRI which included a scan of five body regions relevant to the diagnosis of ALS including the tongue, both shoulders, the paraspinal muscles and both lower legs. In each body region the acquisition protocol consisted of a T1 weighted image as anatomical reference, a Short Tau Inversion Recovery (STIR) image which is sensitive to denervation in muscle ^20^, and a PGSE MUMRI sequence to measure fasciculations. In the case of the tongue to minimise volitional activity of the muscle (i.e. swallowing) the PGSE acquisition was split into three identical blocks, and we asked the participants to swallow in between blocks and to refrain from swallowing during imaging. Full MRI protocol details are shown in tables 1 & 2 for the scanners included in this study. Parameters were matched as closely as possible between scanners. Example images for each body region and scan type are shown in figure 3. Following the MRI scan informal feedback was collected from the participants on their experience of the scan.

**Figure 3:**
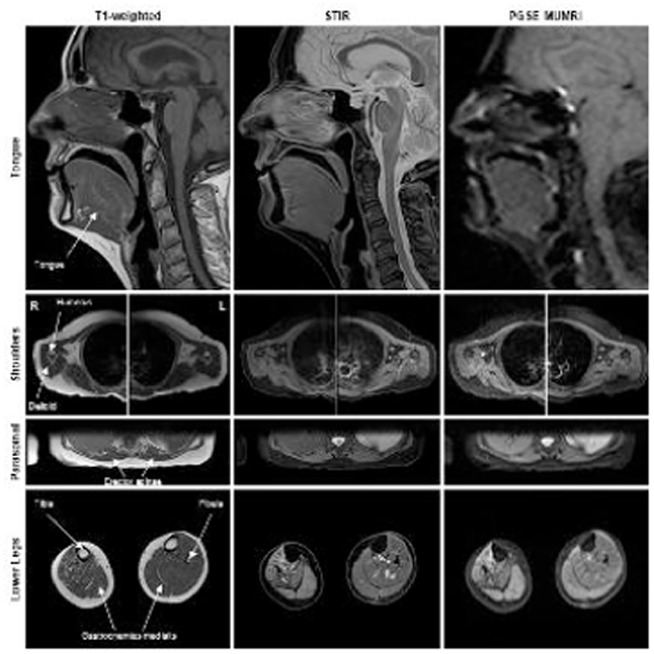
Example MR images from each body region and scan type included in the protocol, images shown in radiological format. Top to bottom: (Tongue, Shoulders, Paraspinal and Lower Legs); right to left: T1 weighted, STIR and PGSE MUMRI. Note shoulders were acquired in separate acquisitions (R – Right, L – Left). Anatomy indicated by white arrows.

There were no requirements for participants to be followed up in this study. For those patients where a diagnosis was not available at the time of scanning, clinicians will be able to provide this information from participants’ medical records when available.

### Patient public involvement and engagement

The FINALSUM cohort study was developed based on patient public involvement and engagement (PPIE) input; from the outset there was significant engagement with the motor neurone disease association (MNDA) to gather patient views on the use of MUMRI as a diagnostic tool. Extensive feedback was received from 3 patient representatives including the following quotes:

“This sounds like a great thing. It personally took 12 months for my diagnosis, and my speech had deteriorated so much, the banking of my speech wasn’t good at all”, “As someone living with MND I personally have experienced that dreadful eternity between being told I may well have MND to actually having it confirmed. I want to see that delay minimised and see hope in the proposed research that this will be achieved eventually.”

“Whilst the early diagnosis will benefit people with MND I also consider it very positive that this will enable the increase in fasciculations to be monitored, and this may offer a more accurate prognosis or better understanding of how the condition develops.”

As well as input during the protocol development for the study, participants in the FINALSUM cohort had the opportunity to provide feedback on their experience of the MUMRI scan. Many participants compared the scan experience favourably with that of existing diagnostic tests such as EMG describing the experience as ‘positive’ and ‘relaxing’. Participants also compared the MUMRI scan experience to previous MRI scans; it was noted that the MUMRI scan was shorter in duration than a standard MRI. Participants provided feedback that scanning one body region at a time allowed them to remain comfortable throughout. Re-positioning during coil changes ensured they were not overwhelmed. We acknowledge that participants with bulbar-onset ALS found it more difficult to keep the tongue still during scanning and this will feed into future development work of the MUMRI technique. Where tongue images produced artefacts, scan images from other body regions contributed to the overall assessment.

### Findings to date

This cohort description describes the demographic and clinical characteristics of the FINALSUM cohort as well as the procedures and measures. Figure 2 depicts the flow of participants throughout the study. A total of 94 people who attended secondary care clinics were assessed for eligibility. Some people had contraindications to MR safety so were excluded from participation, a small number of participants who initially showed interest did not respond to further communications, one person passed away before the MUMRI scan. A total of 65 participants were scanned successfully and the average time to complete the MRI scan was 1 hr 15 minutes (range 50 min – 2 hr 10 minutes) inclusive of repositioning coils and the patient between sequences. The total active scanning time of all sequences was between 27 minutes 51 seconds and 38 minutes 46 seconds, depending on site (table 1). It is important to highlight the total scanning time for the MUMRI sequences alone was approximately 15 minutes of this total time. This highlights that MUMRI would be relatively quick to implement as a stand-alone MR sequence. Furthermore, the majority of the total time to complete the MRI scan was due to acquiring other anatomical sequences and patient repositioning, this will be streamlined in any future study. Across the six participating centres the number of participants recruited per centre varied, site 1: n = 12, site 2: n = 16, site 3: n = 12, site 4: n = 7, site 5: n = 11, and site 6: n = 7.

**Table 1.** Acquisition parameters common to all sites, by body region.

| **Parameter** | **Tongue** | **Shoulder** | **Paraspinal** | **Lower legs** |
|---|---|---|---|---|
| Field of view (mm) | 264 x 264 | 288 x 288 | 384 x 384 | 384 x 384 |
| Slice thickness / gap (mm) | 5 / 1.2 | 10 / 5 | 10 / 5 | 10 / 5 |
| In-plane resolution, T1 & STIR (mm) | 1 × 1 | 1 × 1 | 1 × 1 | 1 × 1 |
| In-plane resolution, PGSE (mm) | 2.5 × 2.5 | 2 × 2 | 2 × 2 | 2 × 2 |
| Number of slices T1/STIR/PGSE | 5/5/5 | 12/12/6 | 6/6/6 | 6/6/6 |
| **T1** TR (ms) / averages | 550 / 1<sup>a</sup> | 550–600 / 1 | 550–560 / 1 | 550 / 1 |
| **STIR** TR (ms) / averages | 4800<sup>b</sup> / 3 | 4800 / 3 | 4800 / 3 | 4800 / 3 |
| **PGSE** TR (ms) | 1000 | 2000 | 2000 | 2000 |
| **PGSE** b-value (s/mm<sup>2</sup>), direction | 20, RL | 150, FH | 150, FH | 150, FH |
| **PGSE** repetitions / averages | 30 × 3<sup>c</sup> / 1 | 100 / 1 | 100 / 1 | 100 / 1 |

<sup>a</sup> Site 1 used 2 averages. <sup>b</sup> Site 5 used TR 1500 ms. <sup>c</sup> Repeated in 3 separate blocks of 30 repetitions to minimise swallowing artefact.
FH, foot–head; PGSE, pulsed gradient spin echo; RL, right–left; STIR, short tau inversion recovery; TR, repetition time; TE, echo time.

A total of three image types (T1, STIR, PGSE-MUMRI) and five body regions (tongue, both shoulders, paraspinals, lower legs) in 65 participants gives 65 x 3 x 5 = 975 available datasets. On inspection 38 of these datasets were removed from future analysis due to either technical issues or patient issues preventing the scan. The most common reason for unusable data was patient body habitus preventing imaging, particularly in the shoulders, this may be due to the bore size of the scanner (given in table 2). Further information is given in figure 4. This provided 937 data sets for analysis demonstrating a very low imaging failure rate of ∼ 4%. This is comparable to the rate of failure in diagnostic MR in general (based on local audit). These findings highlight the protocol was delivered across six centres with a usable data from at least 2 body regions in 64 of 65 scanned participants. MUMRI could be easily implemented as a routine screening or diagnostic MRI scan.

**Figure 4:**
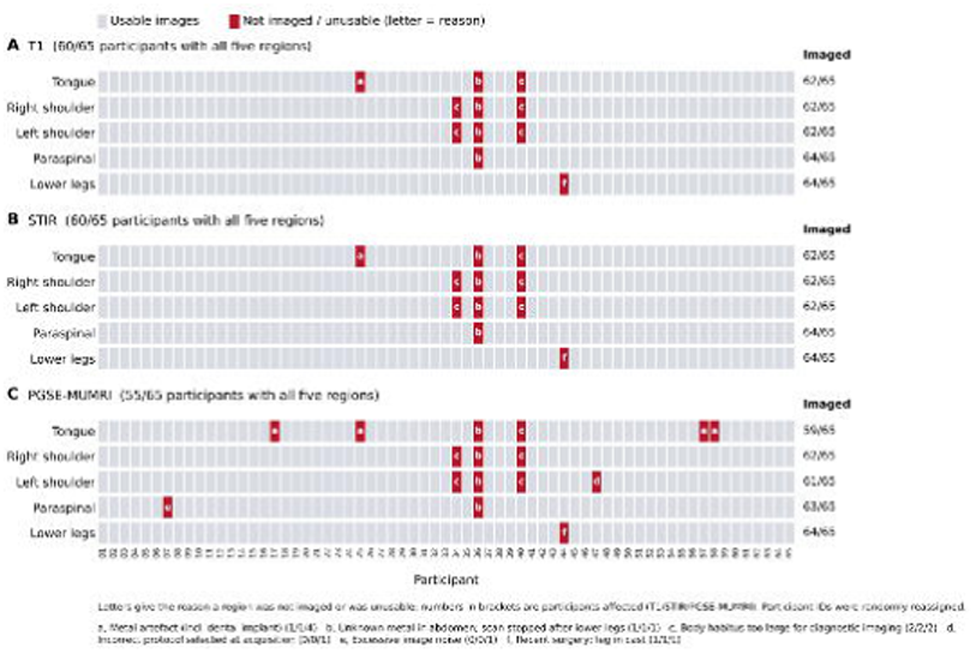
Number of usable images acquired per participant for each image type. A) T1, B) STIR, C) PGSE-MUMRI. Red rectangles indicate unusable images. In each square the letter indicates the reason for exclusion and corresponds to text in the footnote.

**Table 2.**
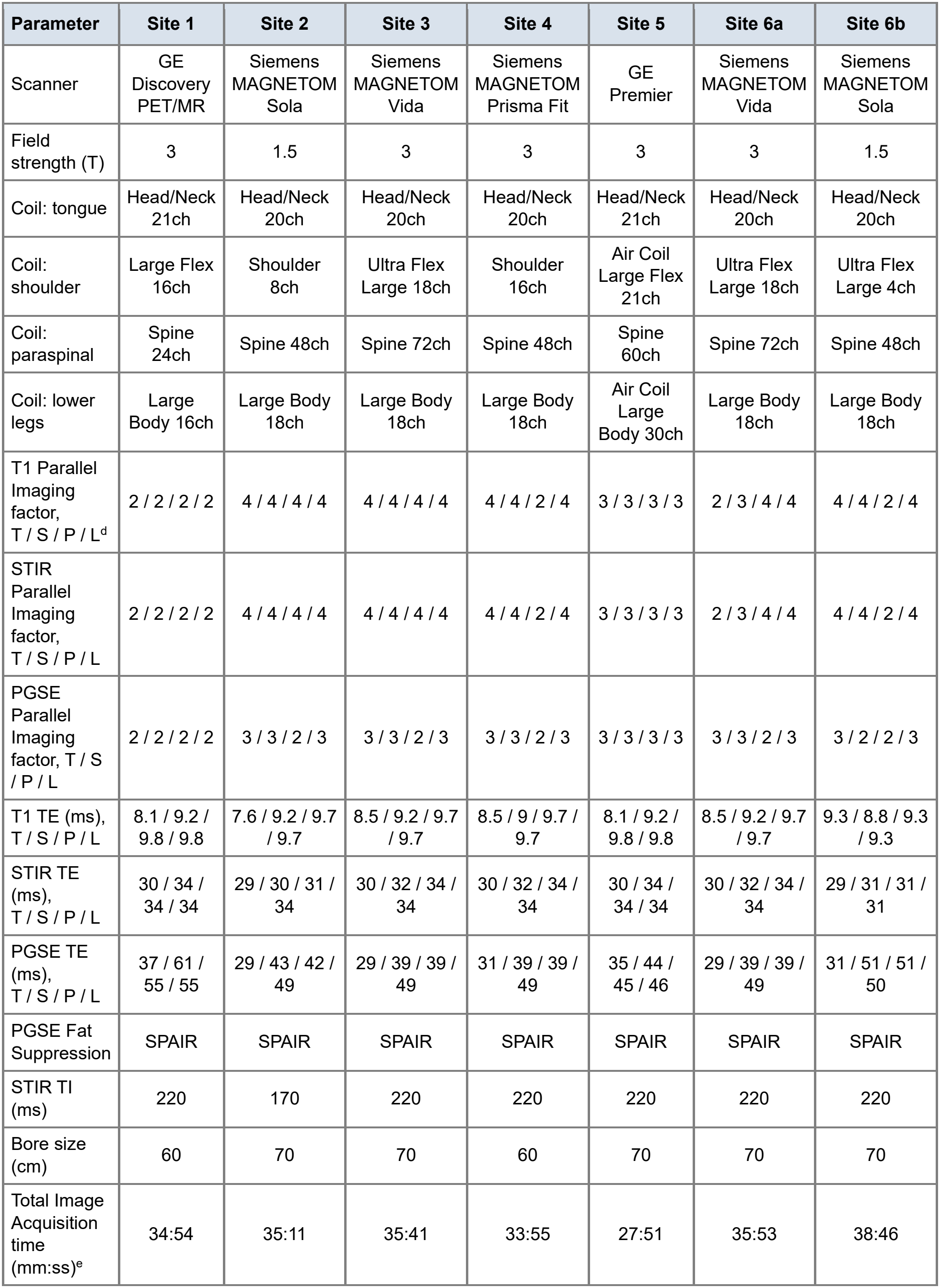
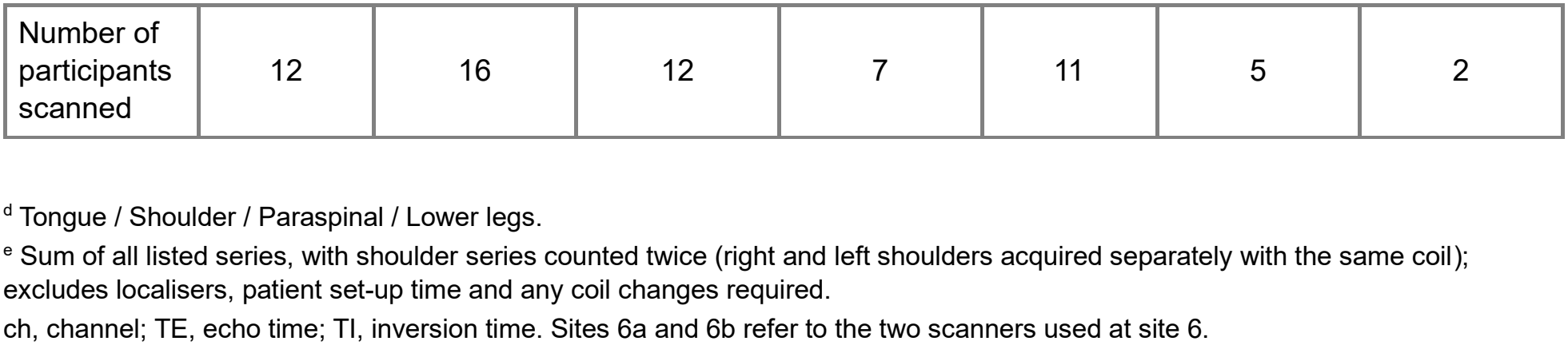
Site-specific scanner hardware and parameters.

### Clinical Classifications

Across the 65 participants the average age at symptom onset was 56 years (range: 26 –81 years). A total of 21 patients demonstrated visible fasciculations in the tongue, 46 in the upper limb, 16 in the thoracic and 41 in the lower limb muscles.

A total of 44 patients had confirmed ALS as per the Gold Coast ALS Classification Criteria at the time of assessment^15^. The average time since diagnosis at the time of the assessment was 15 months (range 1 – 84 months). The breakdown by site of symptom onset was lower limb onset 41 %, upper limb onset 36 %, bulbar onset 21 % and thoracic onset 2 %. Other motor neurone diseases included progressive muscular atrophy PMA (n = 5), primary lateral sclerosis PLS (n = 3) and progressive bulbar palsy (n = 1). Figure 5 shows cohort demographics in terms of diagnosis and ALS classification. The average ALSFRS-R across the cohort was 40.0 (SD = 5.2, range 24 -48). 46.2% of patients were taking Riluzole at the time of screening. 5 participants from the FINALSUM cohort were involved in commercial drug trials and with consent from the commercial sponsor those participants were allowed to participate in the FINALSUM study. Of the remaining 12 participants a total of 3 had a diagnosis of benign cramp fasciculation syndrome and 1 participant had a diagnosis of multi-focal neuropathy with conduction block. The remaining 8 participants did not have a diagnosis at the time of assessment but will be followed up prospectively through clinical note review. Across the whole cohort the average number of routine MRI scans which participants had undergone since symptom onset was 1.5 (range 0 – 7), of the patients with a confirmed diagnosis of ALS 41 out of 44 had previously undergone MRI.

**Figure 5:**
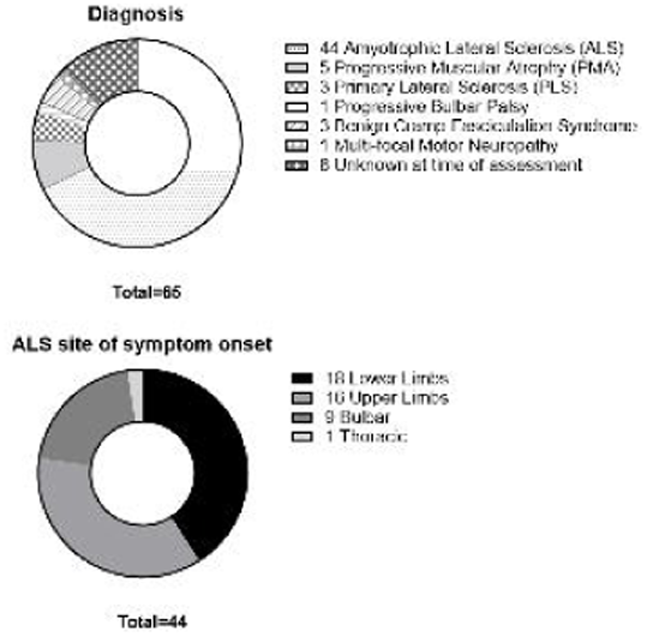
Pie charts showing participant demographics in terms of diagnosis and ALS classification. Above) Total cohort description of diagnosis. Below) Breakdown of type of ALS patients had at the time of assessment.

### Strengths and limitations

There are several strengths in the FINALSUM study, primarily the development and creation of the FINALSUM consortium multi-centre imaging network across England and Scotland. This will allow the set-up of future imaging studies using MUMRI in ALS to be accelerated. The study was developed based on engagement and collaboration with patients and charitable organisations; understanding the lived experience of the diagnostic process of patients with ALS ensures this research is addressing the priorities of those with ALS minimising the time between suspecting and diagnosing ALS. Across the 6 participating centres the MUMRI protocol was implemented on 2 makes and 5 models of MRI scanner testing the protocol on a range of different field strengths across NHS and academic settings. The protocol was implemented with minimal radiographer training, and the low imaging failure rate demonstrates that it would be feasible to apply MUMRI at scale in future studies.

Our study had some limitations which are important to address. As a secondary objective we wanted to begin to explore the specificity of the MUMRI technique in distinguishing ALS from disease mimics. Whilst we have collected data in mimics this was a small number of the final participants who were scanned. Therefore, here any analysis comparing ALS with mimics will be exploratory, and in any future study this will need to be addressed through an adequately powered comparison of ALS and disease mimics. Secondly, we didn’t acquire prospective data in this study from a Philips manufactured MR system, one of the three main suppliers of MRI scanners to the NHS. However, the lead site has access to retrospective imaging data from 10 ALS patients acquired on a Philips system which can be used a comparator in this study ^14^. Finally, the number of participants was somewhat heterogenous between centres, with the lead site collecting data in 16 patients compared to 7 at other sites. This will be accounted for in future statistical analysis.

### Future plans

Recruitment of 65 participants across six centres resulted in a large dataset comprising primarily of patients with a confirmed diagnosis of ALS but also including some patients with disease mimics. Across the 6 participating centres the MUMRI protocol was implemented on 3 makes and 6 models of MRI scanner. The data collected is well suited to answer the aims of the FINALSUM study which are to assess if fasciculation rate varies significantly between scanner manufacturer and field strength. Future analysis of all MR data will include PGSE images from which a fasciculation frequency per body region will be derived using custom written software. Fasciculation frequency will be compared between centres using a generalised linear mixed model (GLMM) analysis. A vendor comparison of Siemens vs. GE, and a field strength comparison of 1.5 T vs. 3 T will also be made using GLMM analysis. It is hypothesised that fasciculation frequency will not vary between centres, magnet make or field strengths. Analysis of T1 weighted images which will be graded with a Mercuri score^21^ to qualitatively assess muscle fat infiltration and STIR images will be graded for muscle hyperintensity as evidence of denervation^22^. Due to a low number of disease mimics only exploratory analyses will be performed to compare fasciculation frequency in ALS patients with disease mimics. These data analyses will answer crucial questions for the MUMRI technique and allow for larger multi-centre studies to be performed bringing this technology closer to benefitting patients living with ALS.

## Data Availability

Anonymised data are available upon reasonable request. Requests are to be made to the corresponding author.

## Collaboration

The FINALSUM consortium invites researchers to contact the corresponding author to discuss collaborations.

## Ethics statement

### Patient consent for publication

Not applicable.

### Ethical opinion

The study and protocol was reviewed by London Hampstead Research Ethics Committee and issued REC Favourable opinion and HRA approval. Reference: 24/PR/0706 dated 31^st^ July 2024.

## Acknowledgements

We would like to thank the participants for giving up their time to take part in the study. We would like to thank the radiographer teams from the different sites who conducted the scans, namely: from Newcastle - Philippa Bird, Louise Jordan, Lisa Cox and Leoana Matterson; from Leeds - Emma Price; from Dundee - Baljit Jagpal and Claire Berwick; from Kings College London - Philippa Bridgen and Pierluigi Di Cio; from Oxford Joana Leal Pelado and from Sheffield - David Capener.

## Multi-site MRI acquisition protocol

## References

1. Feldman EL, Goutman SA, Petri S, et al. Amyotrophic lateral sclerosis. Lancet 2022;400(10360):1363–80. doi: 10.1016/S0140-6736(22)01272-7 [published Online First: 20220915]

2. Andrews J, Jackson C, Heiman-Patterson T, et al. Real-world evidence of riluzole effectivness in treating amyotrophic lateral sclerosis. Amyotrophic Lateral Sclerosis and Frontotemporal Degeneration 2020;21(7-8):509–18.

3. Nachum-Dadon M, Melamed E, Offen D. The “Dying-Back” Phenomenon of Motor Neurons in ALS. Journal of Molecular Neuroscience 2011;43:470–77.

4. García-Casanova P, Vázquez-Costa J. Advances in the early diagnosis of amyotrophic lateral sclerosis. Expert Review of Neurotherapeutics 2025;25(4):415–25.

5. Association MND. Red Flag diagnosis tool 2026 [Available from: https://www.mndassociation.org/professionals/management-of-mnd/management-by-specific-professions/information-for-gps/red-flag-diagnosis-tool accessed 30/11 2026.

6. Reynolds SJ, Chhetri SK. Specialist referrals and diagnostic delays in motor neurone disease: Mapping patients’ journey through hoops and hurdles in healthcare. Clin Med (Lond) 2024;24(4):100228. doi: 10.1016/j.clinme.2024.100228 [published Online First: 20240714]

7. Falcão de Campos C, Gromicho M, Uysal H, et al. Delayed Diagnosis and Diagnostic Pathway of ALS Patients in Portugal: Where Can We Improve? Frontiers in Neurology 2021;12

8. Swash M. Shortening the time to diagnosis in ALS: the role of electrodiagnostic studies. Amyotrophic Lateral Sclerosis and Frontotemporal Degeneration 2009:S67–S72.

9. Strong M, Abrahams S, Goldstein L, et al. Amyotrophic lateral sclerosis - frontotemportal spectrum disorder (ALS-FTSD): Revised diagnostic criteria. Amyotrophic Lateral Sclerosis and Frontotemporal Degeneration 2017;18:153–74.

10. Wang S, Melhem ER, Poptani H, et al. Neuroimaging in amyotrophic lateral sclerosis. Neurotherapeutics 2011;8(1):63–71. doi: 10.1007/s13311-010-0011-3

11. Bashford JA, Wickham A, Iniesta R, et al. The rise and fall of fasciculations in amyotrophic lateral sclerosis. Brain Commun 2020;2(1):fcaa018. doi: 10.1093/braincomms/fcaa018 [published Online First: 20200220]

12. de Carvalho M, Swash M. Fasciculation potentials and earliest changes in motor unit physiology in ALS. J Neurol Neurosurg Psychiatry 2013;84(9):963–8. doi: 10.1136/jnnp-2012-304545 [published Online First: 20130216]

13. Heskamp L, Birkbeck M, Baxter-Beard D, et al. Motor Unit Magnetic Resonance Imaging (MUMRI) in Skeletal Muscle. Journal of Magnetic Resonance Imaging 2024;60:2253–71.

14. Heskamp L, Birkbeck MG, Hall J, et al. Whole-body fasciculation detection in amyotrophic lateral sclerosis using motor unit MRI. Clin Neurophysiol 2024;161:246–55. doi: 10.1016/j.clinph.2024.02.016 [published Online First: 20240218]

15. Turner MR, Group UMCS. Diagnosing ALS: the Gold Coast criteria and the role of EMG. Pract Neurol 2022;22(3):176–78. doi: 10.1136/practneurol-2021-003256 [published Online First: 20220106]

16. Ohnari K, Mafune K, Adachi H. Fasciculation potentials are related to the prognosis of amyotrophic lateral sclerosis. PLoS ONE 2024;19:e0313307.

17. Shimizu T, Fujimaki Y, Nakatani-Enomoto S, et al. Complex fasciculation potentials and survival in amyotrophic lateral sclerosis. Clin Neurophysiol 2014;125(5):1059–64. doi: 10.1016/j.clinph.2013.10.052 [published Online First: 20131128]

18. Sivey P, Wen J. The effect of community diagnostic centres on volume and waiting time for diagnostic procedures in the UK. Health Policy 2024;147:105101. doi: 10.1016/j.healthpol.2024.105101 [published Online First: 20240614]

19. Heskamp L, Schlaffke L, Forsting J, et al. Fasciculation distribution in a healthy population assessed with diffusion tensor imaging. Physiol Rep 2025;13(6):e70247. doi: 10.14814/phy2.70247

20. Fleckenstein J, Watumull D, Conner K, et al. Denervated human skeletal muscle: MR imaging evaluation Radiology 1993;187

21. Mercuri E, Pichiecchio A, Allsop J, et al. Muscle MRI In Inherited Neuromuscular Disorders: Past, Present, and Future. Journal of Magnetic Resonance Imaging 2007;25:433–40.

22. Morrow JM, Matthews E, Raja Rayan DL, et al. Muscle MRI reveals distinct abnormalities in genetically proven non-dystrophic myotonias. Neuromuscul Disord 2013;23(8):637–46. doi: 10.1016/j.nmd.2013.05.001 [published Online First: 20130627]

23. Whittaker RG, Porcari P, Braz L, et al. Functional magnetic resonance imaging of human motor unit fasciculation in amyotrophic lateral sclerosis. Ann Neurol 2019;85(3):455–59. doi: 10.1002/ana.25422 [published Online First: 20190205]

